# Visit-to-Visit Blood Pressure Variability and Adverse Outcomes in Patients With Hypertension

**DOI:** 10.64898/2026.12.22.26371275

**Authors:** Jiancheng Ye, Sai Praneeth Kumar

## Abstract

**Background:** Visit-to-visit blood pressure variability (BPV) predicts cardiovascular events and death in trials and research cohorts. Its prognostic value when estimated from routine blood pressure (BP) measurements remains uncertain.

**Methods:** This retrospective cohort study used MIMIC-IV data. Eligible patients had an inpatient hypertension diagnosis and Online Medical Record BP measurements on at least 3 days spanning at least 90 days within 365 days of their first admission coded for hypertension. We analyzed systolic variation independent of the mean (VIM) per 1-SD increment and by quartile. The primary outcome was all-cause mortality within 365 days of the last BP measurement. We sequentially adjusted ridge-penalized Cox models for demographics, mean BP, comorbidities, antihypertensive treatment, and prior intensive care.

**Results:** Of 88,103 patients with hypertension, 23,767 were included. Within 365 days, 2,067 (8.7%) died, including 1,194 within 90 days. Crude mortality increased from 49.9 deaths per 1,000 person-years in the lowest VIM quartile to 118.8 per 1,000 person-years in the highest. In the fully adjusted model, each 1-SD increment in VIM was associated with higher mortality (hazard ratio [HR] 1.03; 95% CI 1.02–1.05; E-value 1.22). The association was nonlinear (P<0.001), with risk increasing up to the median VIM. VIM was associated with mortality within 90 days (HR 1.03; 95% CI 1.01–1.04), but excluding these deaths weakened the association (HR 1.01; 95% CI 0.99–1.03). VIM was not associated with cardiovascular readmission (subdistribution HR 0.98; 95% CI 0.91–1.07) but showed a weak positive association with injury-related hospitalization, the negative-control outcome (HR 1.02; 95% CI 1.00–1.03).

**Conclusions:** In patients with hypertension, visit-to-visit systolic BPV derived from routine records was independently associated with 1-year mortality, largely reflecting early deaths. We found no association with cardiovascular readmission. Routinely measured BPV appears to be a marker of short-term clinical vulnerability.

## INTRODUCTION

Hypertension affects about one in three adults worldwide and is the leading modifiable risk factor for cardiovascular disease and premature death [1, 2]. Clinical guidelines use average blood pressure (BP) to define hypertension and guide diagnosis and treatment [3, 4]. Yet even among patients with similar mean BP, the magnitude of BP fluctuations between visits varies considerably. In post hoc analyses of randomized trials and in population cohorts, higher visit-to-visit blood pressure variability (BPV) has been associated with stroke, coronary heart disease, heart failure, and death independently of mean BP [5–8]. For all-cause mortality, meta-analyses have reported a pooled hazard ratio of 1.20 per 5 mm Hg increase in the standard deviation (SD) of systolic BP and a pooled standardized hazard ratio of 1.15 for long-term systolic BPV [9, 10]. Large studies of veterans and participants in a national health screening program have found graded associations across the range of BPV [11, 12]. High BPV may indicate impaired cardiovascular regulation [13]. Antihypertensive drug class, changes in treatment, and adherence also influence BPV [14–16]. Seasonal changes in ambient temperature may also contribute to fluctuations in BP [17]. The lack of standardized methods for measuring and interpreting BPV has limited its use in routine risk assessment [13, 18].

Most evidence on BPV comes from trials and cohort studies in which investigators followed a standardized protocol to measure BP at scheduled visits. In routine care, measurement intervals, devices, and techniques vary [19]. Both the number and timing of measurements affect BPV estimates [20, 21]. In primary care, retention in hypertension care depends in part on the circumstances in which care is delivered [22]. In a US primary care cohort of patients with hypertension, the number of recorded visits varied widely across patients [23]. Patients in poor health have more frequent contact with health care services and thus contribute more BP measurements to electronic health records (EHRs) [24, 25]. BP also declines progressively in the years before death [26]. Consequently, associations between BPV and clinical outcomes may differ in both magnitude and interpretation depending on whether measurements come from routine care or research protocols. Analyses of routine records should therefore account for potential reverse causation and confounding by health status. MIMIC-IV links hospital records from an academic medical center to state death records and to the Online Medical Record (OMR), which includes BP measurements from clinical visits [27, 28]. We used these data to examine whether visit-to-visit systolic BPV, quantified as variation independent of the mean (VIM), was associated with 1-year all-cause mortality in patients with hypertension independently of mean BP and other clinical characteristics. We also examined all-cause and cardiovascular readmissions and assessed the robustness of the findings to alternative exposure definitions, competing risks, reverse causation, and unmeasured confounding.

## METHODS

### Study Design and Data Source

We conducted a retrospective cohort study using MIMIC-IV, a de-identified database of patients admitted through the emergency department or to an intensive care unit (ICU) at Beth Israel Deaconess Medical Center in Boston, Massachusetts, between 2008 and 2019 [27–29]. We obtained patient, admission, diagnosis, prescription, laboratory, and OMR data from the hospital module and ICU stay records from the ICU module. We report the study in accordance with the STROBE and RECORD statements [30, 31].

### Study Population and Time Frame

We identified hypertension from inpatient diagnosis codes (*International Classification of Diseases, Ninth Revision, Clinical Modification* [ICD-9-CM] 401–405 or *Tenth Revision* [ICD-10-CM] I10–I16) in any diagnosis position (Supplementary Table S1). The admission date of the first hospitalization coded for hypertension served as the hypertension anchor. The exposure window extended from the anchor date through 365 days later. To qualify, patients had to have OMR BP measurements on at least 3 distinct days spanning at least 90 days within this window. We used these measurements to estimate BPV and defined the last measurement day in the window as the index date. We ascertained covariates on or before the index date and outcomes after that date (Figure 1A). We excluded patients with pregnancy-related diagnoses or codes for end-stage renal disease (ESRD) or maintenance dialysis recorded on or before the index date. We also excluded 11 patients whose first cardiovascular readmission occurred on the day of discharge from the index hospitalization, leaving no follow-up time for that outcome. All patients were at least 18 years old on the index date, and none died on or before that date.

**Figure 1.**
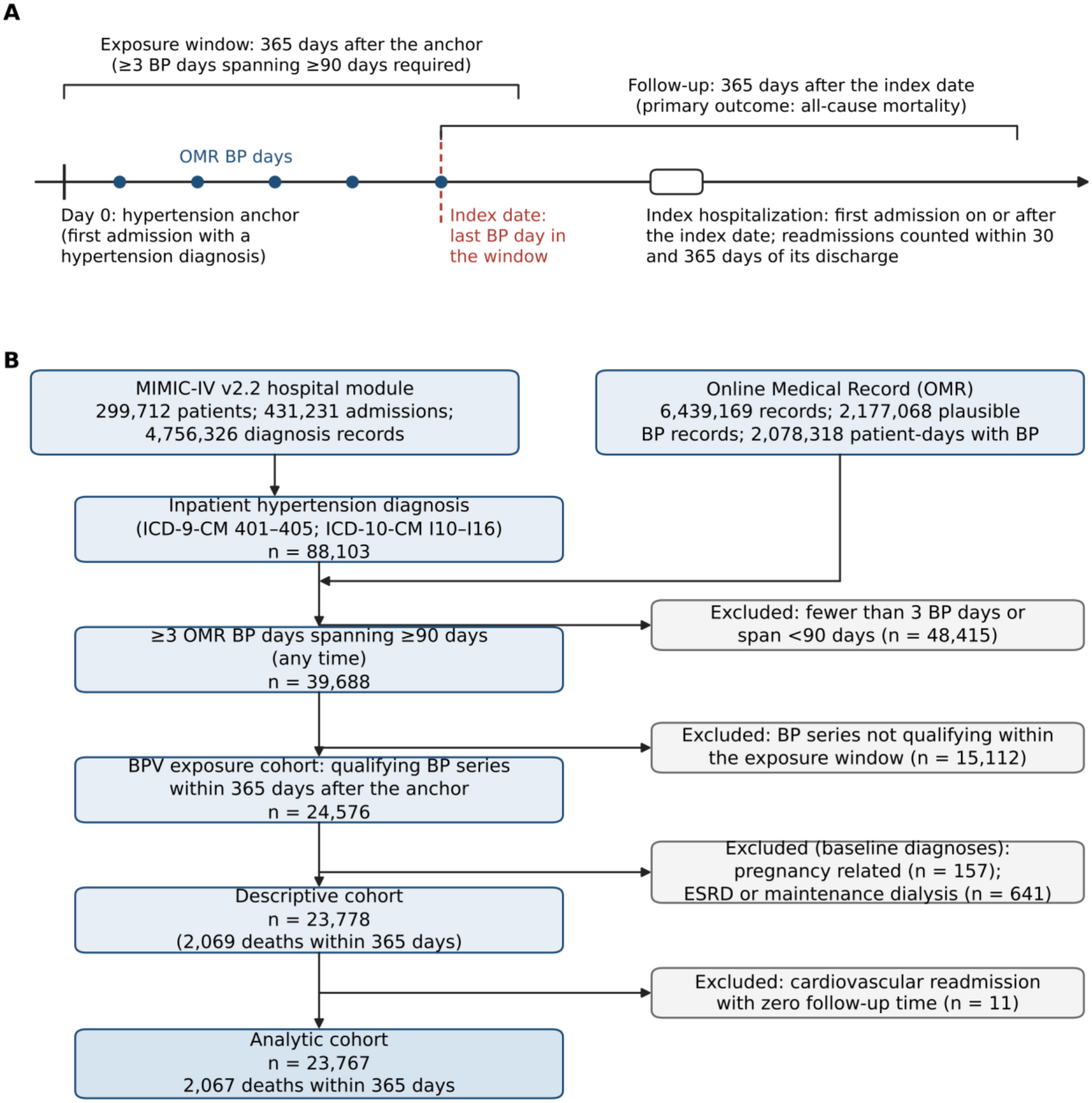
Study design and cohort derivation. **A**, Study timeline. The hypertension anchor was the admission date of the first hospitalization with a hypertension diagnosis. Systolic blood pressure (BP) variability was calculated from Online Medical Record (OMR) measurements recorded within 365 days after the anchor (at least 3 measurement days spanning at least 90 days), and the index date was the last measurement day in this window. All-cause mortality was ascertained during 365 days after the index date; readmission outcomes were counted from discharge of the index hospitalization, the first admission on or after the index date. **B**, Derivation of the study cohort. BPV indicates blood pressure variability; ESRD, end-stage renal disease; and ICD-9-CM and ICD-10-CM, *International Classification of Diseases, Ninth and Tenth Revisions, Clinical Modification*.

### Blood Pressure Measurements and Variability Metrics

We extracted systolic and diastolic values from all OMR BP entries, including position-specific readings. We discarded values outside the plausible ranges of 70–260 mm Hg for systolic BP and 35–160 mm Hg for diastolic BP. For each patient, we averaged readings taken on the same day to obtain a single daily value for each BP measure. Across measurement days in the exposure window, we calculated each patient’s mean and SD of systolic BP, coefficient of variation (CV; SD divided by the mean and multiplied by 100), average real variability (ARV; the mean absolute difference in systolic BP between successive measurement days) [32], and VIM [5]. We calculated VIM as *k* × SD/mean*^x^*, where *x* (1.15) was the slope from regressing the logarithm of the SD on the logarithm of the mean across patients, and *k* was the cohort average of the patient-specific means raised to the power *x*. VIM is designed to be independent of mean BP and has the same units as the SD (mm Hg). We analyzed VIM, the primary exposure, per 1-SD increment (5.35 mm Hg) and by quartile, with the lowest quartile (Q1) as the reference. We used the 24,576 patients with a qualifying BP series both to standardize VIM and to define the quartiles.

### Outcomes

The primary outcome was death from any cause within 365 days after the index date. We identified deaths from hospital records and linked Massachusetts state death records [27]. Secondary outcomes were all-cause readmission within 30 and 365 days and cardiovascular readmission within 365 days. We defined the index hospitalization as the first hospital admission on or after the index date and measured time to readmission from discharge. Patients without an index hospitalization contributed no readmission events. Cardiovascular readmission required a principal diagnosis of coronary heart disease, heart failure, cerebrovascular disease, aortic aneurysm or dissection, hypertensive crisis, or malignant hypertension (Supplementary Table S1). For descriptive analyses, we used the composite of death or cardiovascular readmission within 365 days as a proxy for major adverse cardiovascular events.

### Covariates

Demographic covariates included age on the index date, sex, race, insurance status, and calendar period (MIMIC-IV anchor-year group in 3-year intervals). We obtained race and insurance status from the index hospitalization record and classified both as unknown for patients without an index hospitalization. We also classified race as unknown when it was missing from the record. We identified diabetes, chronic kidney disease (CKD), heart failure, prior myocardial infarction, cerebrovascular disease, atrial fibrillation, and chronic obstructive pulmonary disease (COPD) from diagnosis codes for admissions on or before the index date. Using hospital prescriptions with start dates on or before the index date, we assessed use of angiotensin-converting enzyme inhibitors or angiotensin receptor blockers (ACEi/ARB), diuretics, calcium channel blockers, and β-blockers. We also counted the number of antihypertensive drug classes prescribed, including a fifth class comprising other agents (vasodilators, nitrates, centrally acting agents, and α-blockers; Supplementary Table S1). We defined prior critical illness as an ICU stay that began on or before the index date. We summarized body mass index from the OMR and the most recent laboratory values on or before the index date for descriptive purposes.

### Statistical Analysis

We summarized baseline characteristics of the descriptive cohort overall and by VIM quartile using medians and interquartile ranges (IQRs) or counts and percentages. We compared Q4 with Q1 using standardized mean differences (SMDs) and considered absolute SMDs above 0.10 indicative of meaningful imbalance [33]. We performed no hypothesis tests for these comparisons. We calculated mortality rates per 1,000 person-years with exact Poisson 95% confidence intervals (CIs) and reported readmissions as cumulative proportions.

We estimated the association between VIM and 365-day mortality using a series of nested Cox proportional hazards models [34]. Model 1 included only VIM. Model 2 added age, sex, race, insurance status, and calendar period, and Model 2B further adjusted for mean systolic and diastolic BP. Model 3, the primary model, added diabetes, CKD, heart failure, prior myocardial infarction, cerebrovascular disease, atrial fibrillation, COPD, the number of antihypertensive drug classes, use of ACEi/ARB, diuretics, calcium channel blockers, and β-blockers, and prior ICU stay. We also fitted Model 3 with VIM categorized by quartile. To retain the same 23,767 patients in all models, we excluded laboratory and anthropometric variables and covariates with extensive missing data (estimated glomerular filtration rate from the OMR, troponin, and admission type for the index hospitalization) (Supplementary Table S2). We tested the proportional hazards assumption using scaled Schoenfeld residuals [35]. To examine the shape of the association, we modeled VIM using a cubic B-spline with interior knots at the 35th and 65th percentiles and adjusted for the Model 3 covariates. We used a likelihood ratio test to compare this model with one that included a linear term for VIM [36].

We fitted Cox models for the primary, secondary, and sensitivity analyses by maximizing the partial likelihood with a ridge (L2) penalty on the regression coefficients (penalizer set to 0.5 in the lifelines library) [37, 38]. We fitted the spline, interaction, and Fine–Gray models without penalization. We analyzed all-cause readmission within 30 and 365 days using Cox models adjusted for the Model 3 covariates. Patients who died remained in the risk set until the end of the corresponding follow-up window. For cardiovascular readmission, we fitted both a Cox model with the same specification and a Fine–Gray subdistribution hazard model that treated death as a competing event [39, 40]. We estimated the cumulative incidence of cardiovascular readmission by VIM quartile using the Aalen–Johansen estimator.

To assess sensitivity to model specification, we used propensity score weighting to compare patients in Q4 with those in Q1–Q3 [41]. We estimated propensity scores by logistic regression using balanced class weights and the Model 3 covariates. We derived inverse probability of treatment weights (IPTW) and overlap weights [42, 43]. For IPTW, we truncated propensity scores at 0.01 and 0.99 and weights at the 1^st^ and 99^th^ percentiles. We assessed covariate balance using weighted SMDs and fitted weighted Cox models with robust variance estimators. We examined whether the association varied by age (<65 vs ≥65 years), sex, race, diabetes, CKD, mean BP during the exposure window (<140/90 vs ≥140/90 mm Hg), or number of antihypertensive drug classes. We fitted Model 3 separately within each subgroup, excluding subgroups with fewer than 100 patients or fewer than 10 deaths. To test for interaction, we added product terms for VIM and the subgroup variable to Model 3.

In sensitivity analyses, we substituted SD, CV, or ARV for VIM and varied the minimum number of BP measurement days to 4 or 5. We also stratified patients by the time spanned by their BP measurements (90–179, 180–269, and 270–365 days). To examine how the association varied over time, we fitted separate models for deaths at 0–90, 91–180, and 181–365 days among patients alive at the start of each interval. We repeated the analysis after excluding deaths within the first 90 days, equivalent to a 90-day landmark analysis [44], and again after excluding deaths within the first 180 days. In separate analyses, we excluded patients with a prior ICU stay, excluded those with a baseline proxy for terminal illness (codes for secondary or unspecified malignant neoplasm or a palliative care encounter), or restricted the cohort to patients with recorded race. Finally, we added proxies for health care utilization (number of BP measurement days, time spanned by BP measurements, and comorbidity count) to Model 3 [24]. We standardized the exposure within the sample analyzed whenever we used alternative metrics or restricted the cohort according to the number of measurement days, early deaths, or prior ICU exposure.

The negative-control outcome was injury-related hospitalization within 365 days after the index date (any ICD-9-CM diagnosis code from 800 to 999 or any ICD-10-CM code beginning with S, T, V, W, X, or Y). Apart from possible falls related to hypotension, BPV is unlikely to have a substantial causal effect on injury. However, frailty and health care utilization may confound the associations of BPV with both injury and mortality [45]. We analyzed the negative-control outcome with and without adjustment for utilization proxies. We calculated E-values for the Model 3 hazard ratio and its lower confidence limit [46]. We conducted the analyses in Python 3.12 using lifelines 0.30.3 and scikit-learn, except for the Fine–Gray models, which we fitted in R using the cmprsk package. We considered two-sided P values below 0.05 statistically significant and made no adjustment for multiple comparisons.

## RESULTS

### Study Population

Of 299,712 patients in MIMIC-IV, 88,103 had an inpatient diagnosis of hypertension. In this group, the median number of distinct days with OMR BP measurements was 2 (IQR 0–13). Across the entire record, 39,688 patients (45.0%) had measurements on at least 3 days spanning at least 90 days. Within the exposure window, 24,576 patients had a qualifying BP series. After we excluded 157 patients with pregnancy-related diagnoses and 641 with ESRD or maintenance dialysis, the descriptive cohort comprised 23,778 patients. Excluding a further 11 patients without follow-up for cardiovascular readmission yielded an analytic cohort of 23,767 patients (Figure 1B). Of these, 17,137 (72.1%) had measurements on at least 5 days, and 13,574 (57.1%) had measurements spanning 270–365 days.

### Baseline Characteristics

The median age was 67 years (IQR 58–77), and 52.2% of patients were women (Table 1). Median VIM was 12.2 mm Hg (IQR 9.2–15.7) overall, 7.1 mm Hg in Q1, and 18.6 mm Hg in Q4. The median of patients’ mean systolic BP values was 131 mm Hg and varied little across quartiles (SMD for Q4 vs Q1, 0.02), consistent with the independence of VIM from mean BP (Supplementary Figure S1). Mean diastolic BP was lower in higher quartiles (SMD −0.23). Compared with patients in Q1, those in Q4 were older (SMD 0.30), had more comorbidities (SMD 0.37), and had received prescriptions for more classes of antihypertensive drugs (SMD 0.42). In the analytic cohort, 7,719 patients (32.5%) had diabetes, 3,895 (16.4%) had CKD, and 5,956 (25.1%) had a prior ICU stay. Mean BP during the exposure window was below 140/90 mm Hg in 17,805 patients (74.9%). Race was unknown for 12,091 patients (50.9%), and 12,066 (50.8%) had no hospital admission on or after the index date.

**Table 1.** Baseline characteristics of the descriptive cohort by quartile of systolic VIM.

| **Characteristic** | **Overall<br>(n = 23,778)** | **Q1<br>(n = 5,958)** | **Q2<br>(n = 5,983)** | **Q3<br>(n = 5,962)** | **Q4<br>(n = 5,875)** | **SMD, Q4 vs Q1** |
|---|---|---|---|---|---|---|
| **Demographics** |  |  |  |  |  |  |
| Age, y | 67 (58–77) | 66 (56–75) | 67 (57–76) | 68 (59–77) | 69 (60–79) | 0.30 |
| Female sex, n (%) | 12,414 (52.2) | 3,018 (50.7) | 3,145 (52.6) | 3,174 (53.2) | 3,077 (52.4) | 0.03 |
| **Blood pressure during the exposure window** |  |  |  |  |  |  |
| Mean SBP, mm Hg | 131.0 (123.0–139.4) | 131.1 (123.3–139.4) | 131.4 (123.8–139.4) | 130.5 (122.5–138.8) | 131.0 (122.4–140.0) | 0.02 |
| Mean DBP, mm Hg | 74.4 (68.0–80.3) | 75.7 (69.6–81.2) | 74.8 (68.6–80.7) | 73.9 (67.7–79.8) | 73.1 (66.9–79.4) | −0.23 |
| **Systolic BP variability** |  |  |  |  |  |  |
| VIM, mm Hg | 12.2 (9.2–15.7) | 7.1 (5.4–8.3) | 10.8 (10.0–11.5) | 13.8 (13.1–14.7) | 18.6 (16.9–21.4) | 4.20 |
| SD, mm Hg | 12.1 (9.0–15.7) | 6.9 (5.3–8.2) | 10.7 (9.8–11.7) | 13.7 (12.6–15.0) | 18.8 (16.7–21.9) | 3.64 |
| ARV, mm Hg | 13.0 (9.5–17.4) | 7.7 (5.7–9.9) | 11.8 (10.0–13.8) | 14.8 (12.3–17.7) | 20.0 (16.2–25.1) | 2.38 |
| CV, % | 9.3 (7.0–11.9) | 5.4 (4.1–6.3) | 8.2 (7.6–8.8) | 10.5 (9.9–11.2) | 14.2 (12.9–16.2) | 4.19 |
| **Clinical characteristics** |  |  |  |  |  |  |
| Comorbid conditions, n* | 1 (0–2) | 1 (0–1) | 1 (0–2) | 1 (0–2) | 1 (0–2) | 0.37 |
| Antihypertensive drug classes, n† | 2 (1–3) | 2 (1–3) | 2 (1–3) | 2 (1–3) | 2 (1–3) | 0.42 |
| Body mass index, kg/m<sup>2</sup> | 28.6 (24.9–33.3) | 29.3 (25.6–34.0) | 29.1 (25.3–33.7) | 28.3 (24.7–33.0) | 27.7 (24.2–32.4) | −0.06 |
| Creatinine, mg/dL | 0.9 (0.8–1.2) | 0.9 (0.8–1.1) | 0.9 (0.8–1.2) | 0.9 (0.8–1.2) | 1.0 (0.8–1.3) | 0.04 |
| Glycated hemoglobin, % | 6.0 (5.6–6.8) | 5.9 (5.6–6.7) | 6.0 (5.6–6.7) | 6.0 (5.6–6.8) | 6.0 (5.6–6.9) | 0.12 |
| Hemoglobin, g/dL | 11.8 (9.7–13.3) | 12.1 (9.9–13.6) | 11.9 (9.8–13.4) | 11.8 (9.7–13.2) | 11.5 (9.5–13.0) | −0.15 |

Values are median (interquartile range) unless otherwise indicated. SMDs compare Q4 with Q1 and were calculated from means and pooled SDs for continuous variables and from proportions for sex; absolute values above 0.10 indicate meaningful imbalance. Because SMDs are based on means, they may differ in direction or size from differences between medians for skewed variables. VIM is expressed on the scale of the SD (mm Hg). Laboratory values are the most recent values on or before the index date; body mass index was missing for 8.0%, glycated hemoglobin for 41.7%, creatinine for 0.2% and hemoglobin for 0.2% of patients.
\*Number of the following conditions: diabetes, chronic kidney disease, heart failure, prior myocardial infarction, cerebrovascular disease, atrial fibrillation and chronic obstructive pulmonary disease.
†Angiotensin-converting enzyme inhibitors or angiotensin receptor blockers, diuretics, calcium channel blockers, β-blockers and other antihypertensive agents, from hospital prescription records with a start date on or before the index date.
ARV, average real variability; BP, blood pressure; CV, coefficient of variation; DBP, diastolic blood pressure; Q, quartile; SBP, systolic blood pressure; SD, standard deviation; SMD, standardized mean difference; VIM, variation independent of the mean.

### Outcome Incidence

In the descriptive cohort, 2,069 patients (8.7%) died within 365 days, for a mortality rate of 92.8 deaths per 1,000 person-years (Table 2). Mortality increased across VIM quartiles, from 49.9 deaths per 1,000 person-years in Q1 to 93.0, 111.9, and 118.8 deaths per 1,000 person-years in Q2, Q3, and Q4, respectively. Of the 2,067 deaths in the analytic cohort, 1,194 (57.8%) occurred within 90 days of the index date. The proportion of patients readmitted for any cause within 365 days increased from 18.3% in Q1 to 24.0% in Q4. The corresponding proportions for cardiovascular readmission were 2.4% and 3.2%.

**Table 2.** Outcomes during follow-up by quartile of systolic VIM in the descriptive cohort.

| **Outcome** | **Overall<br>(n = 23,778)** | **Q1<br>(n = 5,958)** | **Q2<br>(n = 5,983)** | **Q3<br>(n = 5,962)** | **Q4<br>(n = 5,875)** |
|---|---|---|---|---|---|
| **All-cause mortality within 365 days** |  |  |  |  |  |
| Deaths, n (%) | 2,069 (8.7) | 288 (4.8) | 522 (8.7) | 617 (10.3) | 642 (10.9) |
| Deaths per 1,000 person-years (95% CI) | 92.8 (88.8–96.8) | 49.9 (44.3–56.0) | 93.0 (85.2–101.3) | 111.9 (103.3–121.1) | 118.8 (109.7–128.3) |
| **Readmission, n (%)\*** |  |  |  |  |  |
| All-cause, within 30 days | 1,921 (8.1) | 422 (7.1) | 499 (8.3) | 490 (8.2) | 510 (8.7) |
| All-cause, within 365 days | 5,147 (21.6) | 1,093 (18.3) | 1,276 (21.3) | 1,370 (23.0) | 1,408 (24.0) |
| Cardiovascular, within 365 days | 645 (2.7) | 143 (2.4) | 153 (2.6) | 162 (2.7) | 187 (3.2) |
| **Composite outcome within 365 days, n (%)** |  |  |  |  |  |
| Death or cardiovascular readmission† | 2,657 (11.2) | 419 (7.0) | 660 (11.0) | 759 (12.7) | 819 (13.9) |

Mortality was ascertained during 365 days after the index date. Person-time was 22,305 person-years in total. CIs for mortality rates are exact Poisson intervals.
\*Readmissions were counted after discharge from the index hospitalization (the first admission on or after the index date); percentages refer to all patients in each column, including those without an index hospitalization.
†A proxy for major adverse cardiovascular events.
Q, quartile; VIM, variation independent of the mean.

### Primary Analysis

Higher VIM was associated with higher 365-day mortality in all models (Table 3). The hazard ratio (HR) per 1-SD increment in VIM was 1.04 (95% CI 1.02–1.06) in Model 1 and changed little after adjustment for demographic characteristics, mean BP, and clinical covariates (Model 3: HR 1.03; 95% CI 1.02–1.05; P<0.001). With Q1 as the reference, the HRs were 1.01 (95% CI 0.97–1.05) for Q2, 1.04 (95% CI 1.00–1.08) for Q3, and 1.05 (95% CI 1.01–1.09) for Q4. The association was nonlinear (likelihood ratio χ^2^ 64.5, 4 degrees of freedom; P<0.001). The adjusted hazard rose steeply across the lower half of the VIM distribution and remained approximately constant above the median (Figure 2). The Schoenfeld residual test indicated no departure from proportional hazards for VIM (P=0.28) but suggested departures for unknown race, unknown insurance status, and White race (Supplementary Table S5). In interval-specific models, VIM was associated with mortality at 0–90 days (HR 1.03; 95% CI 1.01–1.04). We found no association at 91–180 days (HR 1.01; 95% CI 0.99–1.03) or 181–365 days (HR 1.00; 95% CI 0.99–1.02).

**Figure 2.**
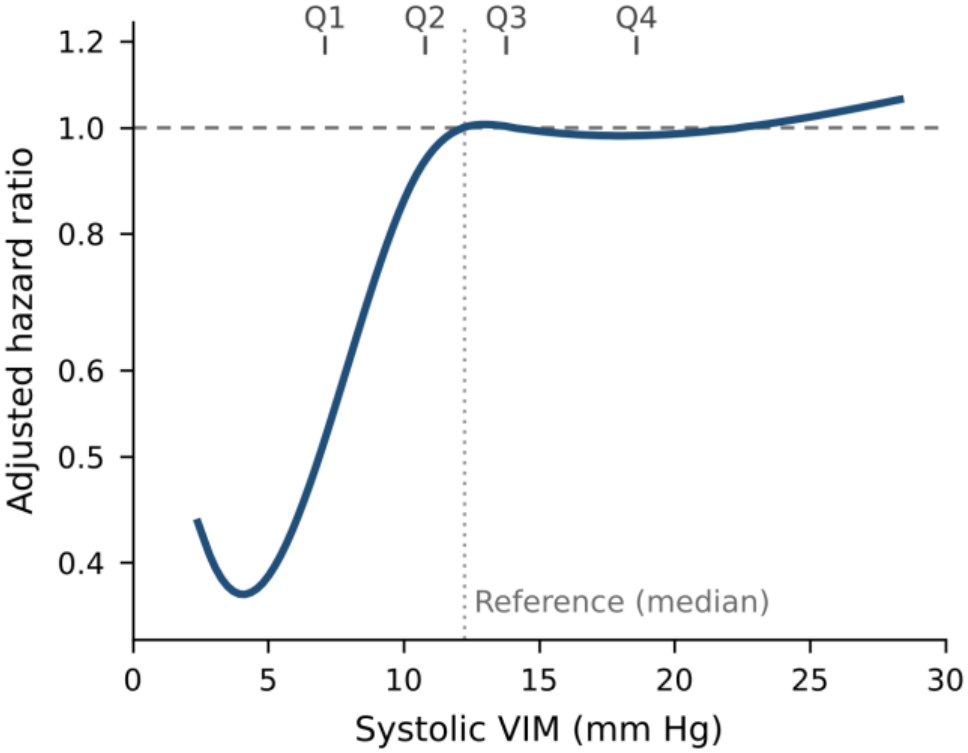
Adjusted association between systolic variation independent of the mean (VIM) and 365-day all-cause mortality. The line shows hazard ratios relative to the median VIM (12.2 mm Hg) from an unpenalized Cox model in which VIM was modeled with a cubic B-spline (interior knots at the 35th and 65th percentiles), adjusted for the Model 3 covariates, and is plotted between the 1st and 99th percentiles of VIM. Ticks labeled Q1 to Q4 mark the median VIM within each quartile. P for nonlinearity <0.001 (likelihood-ratio χ^2^ 64.5, 4 degrees of freedom). The vertical axis is logarithmic. Analytic cohort: 23,767 patients and 2,067 deaths.

**Table 3.** Association of systolic VIM with 365-day all-cause mortality.

| **Model** | **Covariates** | **HR (95% CI)** | **P value** |
|---|---|---|---|
| **Per 1-SD higher VIM (5.35 mm Hg)** |  |  |  |
| Model 1 | VIM only | 1.04 (1.02–1.06) | <0.001 |
| Model 2 | Model 1 + age, sex, race, insurance status and calendar period | 1.04 (1.02–1.06) | <0.001 |
| Model 2B | Model 2 + mean systolic and diastolic BP | 1.04 (1.02–1.05) | <0.001 |
| Model 3 (primary) | Model 2B + comorbidities, antihypertensive treatment and prior ICU stay* | 1.03 (1.02–1.05) | <0.001 |
| **VIM quartile (Model 3 covariates)** |  |  |  |
| Q1 (lowest) |  | 1 (reference) |  |
| Q2 |  | 1.01 (0.97–1.05) | 0.67 |
| Q3 |  | 1.04 (1.00–1.08) | 0.043 |
| Q4 (highest) |  | 1.05 (1.01–1.09) | 0.021 |
| **Test of nonlinearity (Model 3 covariates)†** |  |  |  |
| Cubic B-spline vs linear term | Likelihood-ratio χ<sup>2</sup> 64.5, 4 degrees of freedom |  | <0.001 |

All models included 23,767 patients and 2,067 deaths. Hazard ratios were estimated with Cox models fitted by penalized partial likelihood (ridge penalty; lifelines penalizer 0.5).
\*Diabetes, chronic kidney disease, heart failure, prior myocardial infarction, cerebrovascular disease, atrial fibrillation, chronic obstructive pulmonary disease, number of antihypertensive drug classes, use of angiotensin-converting enzyme inhibitors or angiotensin receptor blockers, diuretics, calcium channel blockers and β-blockers, and an ICU stay beginning on or before the index date.
†Unpenalized Cox models; spline with interior knots at the 35th and 65th percentiles of VIM.
BP, blood pressure; HR, hazard ratio; ICU, intensive care unit; Q, quartile; VIM, variation independent of the mean.

### Secondary Outcomes

We found no association between VIM and all-cause readmission within 30 days (HR 1.01; 95% CI 0.99–1.02; P=0.42) and a weak association within 365 days (HR 1.02; 95% CI 1.00–1.03; P=0.032) (Table 4). Neither the Cox model (HR 1.01; 95% CI 0.99–1.02; P=0.55) nor the Fine–Gray model (subdistribution HR 0.98; 95% CI 0.91–1.07; P=0.71) showed an association between VIM and cardiovascular readmission. Supplementary Figure S2 shows the cumulative incidence of cardiovascular readmission by VIM quartile.

**Table 4.** Secondary outcomes, propensity score–weighted analyses and bias analyses.

| **Analysis** | **Patients** | **Events** | **Estimate (95% CI)** | **P value** |
|---|---|---|---|---|
| **Secondary outcomes (per 1-SD higher VIM)\*** |  |  |  |  |
| All-cause readmission within 30 days, Cox | 23,767 | 1,910 | HR 1.01 (0.99–1.02) | 0.42 |
| All-cause readmission within 365 days, Cox | 23,767 | 5,136 | HR 1.02 (1.00–1.03) | 0.032 |
| Cardiovascular readmission, Cox | 23,767 | 634 | HR 1.01 (0.99–1.02) | 0.55 |
| Cardiovascular readmission, Fine–Gray† | 23,767 | 634 | SHR 0.98 (0.91–1.07) | 0.71 |
| **Propensity score–weighted mortality (Q4 vs Q1–Q3)‡** |  |  |  |  |
| Inverse probability of treatment weighting | 23,767 | 2,067 | HR 1.049 (1.021–1.077) | <0.001 |
| Overlap weighting | 23,767 | 2,067 | HR 1.015 (1.006–1.023) | <0.001 |
| **Bias analyses (per 1-SD higher VIM)\*** |  |  |  |  |
| Mortality, additionally adjusted for utilization§ | 23,767 | 2,067 | HR 1.03 (1.02–1.05) | <0.001 |
| Negative control: injury-related hospitalization | 23,767 | 2,184 | HR 1.02 (1.00–1.03) | 0.073 |
| Negative control, additionally adjusted for utilization§ | 23,767 | 2,184 | HR 1.01 (1.00–1.03) | 0.095 |
| E-value for the Model 3 HR (point estimate; lower confidence limit) |  |  | 1.22; 1.15 |  |

\*Cox models with the Model 3 covariates, fitted with a ridge penalty (lifelines penalizer 0.5). In the readmission models, patients who died remained in the risk set until the end of follow-up; readmissions were counted after discharge from the index hospitalization.
†Unpenalized subdistribution hazard model with death as a competing event.
‡Weighted Cox models with robust variance; estimates shown to three decimal places to distinguish the two weighting methods.
§Number of BP measurement days, span of BP measurements and comorbidity count.
BP, blood pressure; HR, hazard ratio; Q, quartile; SHR, subdistribution hazard ratio; VIM, variation independent of the mean.

### Weighted and Bias Analyses

Both weighting methods balanced the measured covariates. After weighting, all absolute SMDs for numeric covariates were below 0.01 (Supplementary Figure S3). Mortality was higher in Q4 than in Q1–Q3 with both IPTW (HR 1.049; 95% CI 1.021–1.077; P<0.001) and overlap weighting (HR 1.015; 95% CI 1.006–1.023; P<0.001) (Table 4). Further adjustment for proxies of health care utilization left the primary estimate unchanged (HR 1.03; 95% CI 1.02–1.05). Injury-related hospitalization, the negative-control outcome, occurred in 2,184 patients. Its association with VIM was weakly positive and did not reach statistical significance (HR 1.02; 95% CI 1.00–1.03; P=0.073). The estimate was similar after adjustment for utilization proxies (HR 1.01; 95% CI 1.00–1.03; P=0.095). The E-value was 1.22 for the Model 3 point estimate and 1.15 for its lower confidence limit.

### Subgroup Analyses

The association between VIM and mortality was similar across subgroups defined by age, sex, CKD, and number of antihypertensive drug classes (Figure 3). Higher VIM was associated with higher mortality in patients whose mean BP was below 140/90 mm Hg (HR 1.04; 95% CI 1.02–1.07) but not in those with higher mean BP (HR 1.00; 95% CI 0.97–1.04; P for interaction=0.003). The association was weaker in patients with diabetes (HR 1.02; 95% CI 0.99–1.05) than in those without diabetes (HR 1.04; 95% CI 1.02–1.06; P for interaction=0.018). Estimates by race were imprecise, and we could not reliably estimate interaction terms for race. Supplementary Table S3 reports the interaction terms for the other subgroup variables.

**Figure 3.**
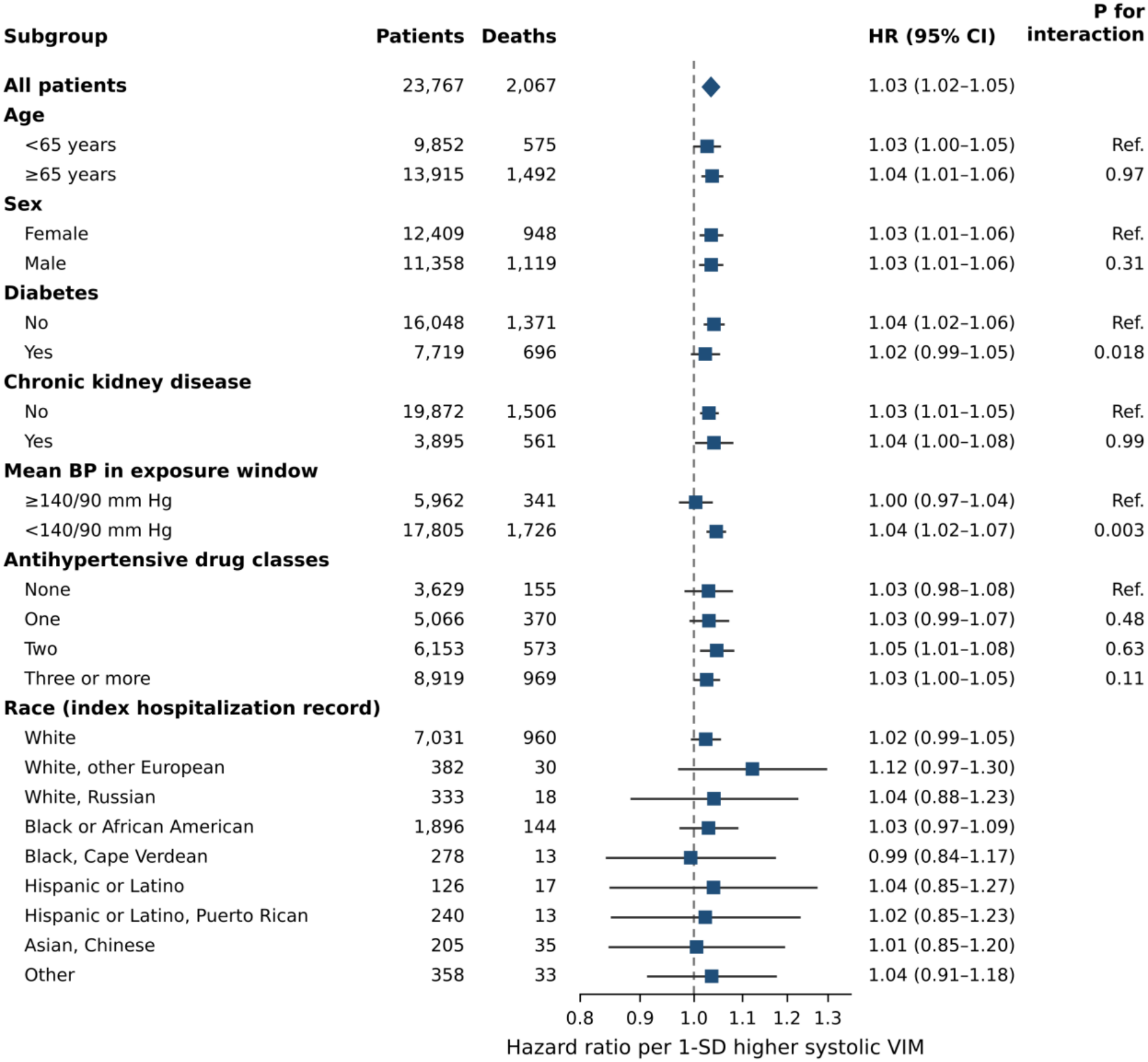
Association between systolic variation independent of the mean (VIM) and 365-day all-cause mortality across subgroups. Squares and horizontal lines show hazard ratios (HRs) per 1-SD higher VIM and 95% CIs from Model 3 fitted within each subgroup (Cox models with a ridge penalty); the diamond shows the full-cohort estimate. P values for interaction were obtained from unpenalized models that included a product term between VIM and the subgroup variable; Ref. denotes the reference level. Race was taken from the index hospitalization record; race categories with fewer than 100 patients or 10 deaths and patients with unknown race (n = 12,091) are not shown, and interaction terms for race could not be estimated reliably. The horizontal axis is logarithmic. BP indicates blood pressure.

### Sensitivity Analyses

Estimates were similar when we substituted CV (HR 1.03; 95% CI 1.02–1.05) or SD (HR 1.02; 95% CI 1.00–1.04) for VIM. ARV showed no association with mortality (HR 1.00; 95% CI 0.98–1.01) (Figure 4; Supplementary Table S4). Requiring at least 4 or 5 measurement days did not change the results. The estimated HR was highest for BP measurements spanning 90–179 days (HR 1.06; 95% CI 1.02–1.09) and lowest for measurements spanning 270–365 days (HR 1.02; 95% CI 1.00–1.05). The association weakened after exclusion of deaths within the first 90 days (HR 1.01; 95% CI 0.99–1.03) or the first 180 days (HR 1.00; 95% CI 0.99–1.02). It persisted after we excluded patients with a prior ICU stay (HR 1.03; 95% CI 1.01–1.05) or a proxy for terminal illness (2,091 patients excluded; HR 1.02; 95% CI 1.00–1.04) and when we restricted the analysis to patients with recorded race (HR 1.02; 95% CI 1.00–1.05).

**Figure 4.**
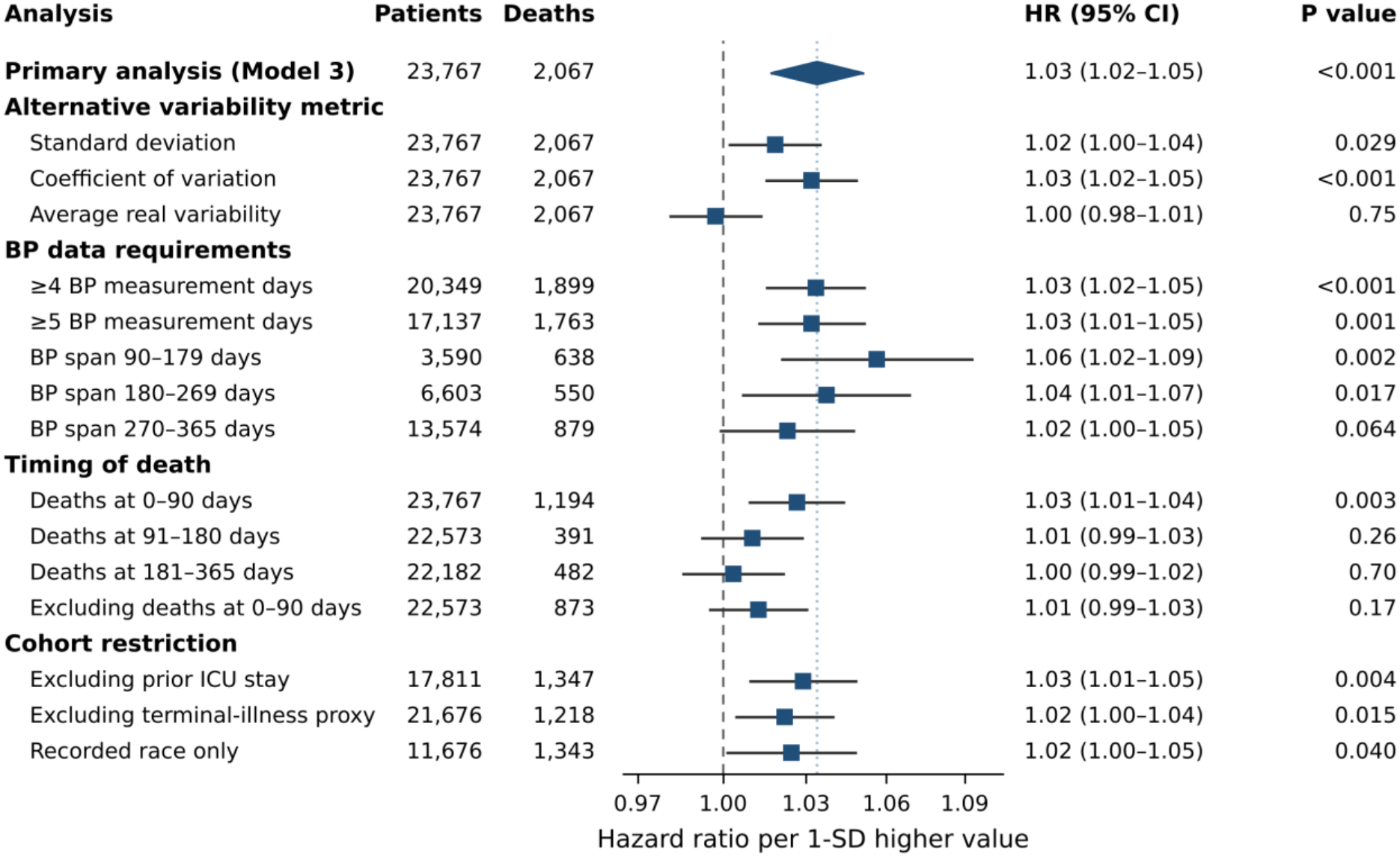
Sensitivity analyses of the association between systolic blood pressure (BP) variability and 365-day all-cause mortality. Squares and horizontal lines show hazard ratios (HRs) per 1-SD higher value of the variability metric and 95% CIs from Cox models with the Model 3 covariates and a ridge penalty; the diamond and dotted vertical line show the primary estimate. In analyses of alternative metrics and of cohorts restricted by the number of measurement days, early deaths or intensive care unit (ICU) exposure, the exposure was standardized within the analyzed sample. Interval-specific models included patients alive at the start of each interval; excluding deaths at 0 to 90 days is equivalent to a 90-day landmark analysis. Additional analyses are listed in Supplementary Table S4. The horizontal axis is logarithmic.

## Discussion

Among 23,767 patients with hypertension receiving care in an academic health system, higher visit-to-visit systolic BPV estimated from routine measurements was associated with higher 1-year all-cause mortality after adjustment for mean BP, comorbidities, and antihypertensive treatment. The dose–response relationship was nonlinear, with risk rising across the lower half of the BPV distribution. In the penalized models, the association was confined to deaths within 90 days of the last BP measurement. VIM showed no association with cardiovascular readmission and a weak positive association with injury-related hospitalization, the negative-control outcome. These findings suggest that routinely measured BPV identifies patients at increased short-term risk of death.

The direction of the association is consistent with findings from trials, cohort studies, and meta-analyses [5–10]. Previous work examined mortality prediction in critically ill patients with hypertension [47]. Our findings extend those from studies of veterans receiving routine outpatient care and participants in repeated national health screenings [11, 12, 48] to a hospital-based population whose BP measurements could come from both inpatient and outpatient encounters [27, 49]. The HR per SD in our penalized models was smaller than the pooled estimates. Differences in estimation methods, BPV metrics, measurement frequency and timing, study populations, and follow-up periods limit direct comparisons. Ridge penalization shrinks coefficients toward the null [37]. Crude mortality rates more than doubled from Q1 to Q4. Both the crude rates and the unpenalized spline model suggested a larger difference in mortality between patients with low and median VIM than the linear penalized estimates implied.

Mortality risk rose with VIM up to approximately the median and then plateaued. This pattern suggests that low BPV identifies a group at lower risk, with little evidence of additional risk at progressively higher values above the median. In subgroup analyses, we observed the association only in patients with mean BP below 140/90 mm Hg. In trials, BPV has likewise been most predictive at lower mean BP and in younger patients [5, 8]. We found no comparable variation by age. In patients with controlled mean BP, high BPV may reflect episodic hypotension, intensive treatment or treatment changes, or declining BP during illness. In patients with uncontrolled BP, mean BP may contribute more to risk.

Several findings suggest that reverse causation and confounding by health status may explain at least part of the observed association, limiting causal inference about BPV. More than half of all deaths occurred within 90 days of the last BP measurement. The association was evident during this period and weakened when we excluded these deaths. VIM was not associated with cardiovascular readmission, the outcome most plausibly linked to hemodynamic instability. In routine care, acute illness, frailty, treatment changes, and declining health often coincide with frequent BP measurements over short periods and large fluctuations between readings. BP also declines progressively in the years before death, most steeply in the final 2 years [26]. Patients with enough measurements to estimate BPV also have more contact with health services,[50] a source of informed presence bias in EHR data [24]. Adjustment for utilization proxies left the estimate unchanged, and the association with the negative-control outcome was weak and statistically nonsignificant. These findings argue against substantial confounding by health care utilization. Falls related to hypotension could also explain a small association with injury. However, these analyses cannot rule out confounding by unmeasured frailty, medication adherence, or social circumstances [16]. The E-values suggest that an unmeasured confounder associated with both VIM and death by risk ratios of approximately 1.2 each could explain the observed point estimate. Risk ratios of approximately 1.15 each could shift the confidence interval to include the null.

Results were consistent across all BPV metrics except ARV and across different minimum numbers of measurement days. ARV depends on the order of measurements and was developed for ambulatory recordings obtained at regular intervals [32]. It may therefore be less suitable for clinical measurements taken at irregular intervals. Retention in hypertension care is influenced by contextual factors that may also affect the availability of repeated BP measurements in routine clinical records [51, 52]. The larger estimate for BP series spanning less than 6 months is consistent with more frequent measurement during periods of clinical instability. Strengths of this study include the use of routine BP measurements from a large health system population, a BPV metric designed to be independent of mean BP, adjustment for mean BP and treatment, and separation of the exposure window from follow-up. We also examined competing risks, reverse causation, informed presence bias, and unmeasured confounding.

Routine EHR data make it possible to estimate visit-to-visit BPV in large populations. Higher BPV identified patients at increased short-term risk of death, but the pattern of associations does not support targeting routinely measured BPV in treatment. Prospective studies are needed to determine whether BPV improves risk prediction beyond mean BP and established risk factors and whether interventions that reduce BPV improve outcomes. Such studies should standardize BP measurement, prespecify exposure windows, ensure complete outcome ascertainment, and use unpenalized methods to estimate absolute and relative risks [13].

## Limitations

There are several limitations. First, MIMIC-IV includes patients admitted through the emergency department or to an ICU at a single academic medical center. We identified hypertension using inpatient diagnosis codes. The findings may therefore have limited applicability to community or primary care populations and to other health systems. Second, device, cuff size, posture, measurement protocol, and timing relative to medication use were not standardized in routine care [19]. OMR readings may come from both inpatient and outpatient encounters and included position-specific measurements [27]. Third, the ridge penalty used in the Cox models shrinks coefficients toward the null and yields narrower confidence intervals than unpenalized maximum likelihood estimation [37]. Fourth, MIMIC-IV records out-of-hospital deaths only through 1 year after a patient’s last hospital discharge [27]. For patients without a subsequent hospitalization, follow-up could extend beyond that period. Incomplete ascertainment of deaths late in follow-up may have contributed to the concentration of recorded deaths early in follow-up, and the extent of underascertainment may have varied with subsequent health care use.

## Conclusions

Among patients with hypertension in a large academic health system, higher visit-to-visit systolic BPV estimated from routine measurements was associated with higher 1-year all-cause mortality independently of mean BP. We found no association with cardiovascular readmission. The nonlinear dose–response relationship, the concentration of the association early in follow-up, and its attenuation after exclusion of early deaths suggest that routinely measured BPV primarily reflects short-term clinical vulnerability. BPV should be regarded as a prognostic marker. Its use as a therapeutic target awaits evidence of an independent causal role from studies with standardized BP measurements and complete outcome ascertainment.

## Abbreviations and acronyms

ACEi/ARB: angiotensin-converting enzyme inhibitor or angiotensin receptor blocker
ARV: average real variability
BP: blood pressure
BPV: blood pressure variability
CKD: chronic kidney disease
COPD: chronic obstructive pulmonary disease
CV: coefficient of variation
DBP: diastolic blood pressure
EHR: electronic health record
ESRD: end-stage renal disease
HR: hazard ratio
ICD-9-CM and ICD-10-CM: *International Classification of Diseases, Ninth and Tenth Revisions, Clinical Modification*
ICU: intensive care unit
IPTW: inverse probability of treatment weighting
OMR: Online Medical Record
Q1–Q4: first to fourth quartiles of VIM
SBP: systolic blood pressure
SHR: subdistribution hazard ratio
SMD: standardized mean difference
VIM: variation independent of the mean

## DECLARATIONS

### Ethics approval and consent to participate

Not applicable.

### Consent for publication

This study used data from the MIMIC-IV database, a publicly available, de-identified database. As the study involved secondary analysis of existing de-identified data and did not involve direct interaction with human participants or access to identifiable private information, informed consent and Institutional Review Board (IRB) approval were waived.

### Availability of data and materials

All data are available at Medical Information Mart for Intensive Care: https://mimic.physionet.org/. The code is available at: https://github.com/rspraneethk2076/MIMIC_Analasys_Visit_Blood_Pressure.

### Competing interests

None.

### Funding

None.

### Authors’ contributions

JY developed the study. SK and JY contributed to the data analyses, interpretation of the results, and the writing of the manuscript. All authors approved the final version of the manuscript.

## Acknowledgements

None.

## Supplementary Material

**Supplementary Table S1.** Diagnosis code and medication definitions.

| **Variable** | **ICD-9-CM codes** | **ICD-10-CM codes** |
|---|---|---|
| **Cohort definition** |  |  |
| Hypertension* | 401–405 | I10–I16 |
| **Baseline exclusions†** |  |  |
| Pregnancy related | 630–679 | O00–O9A, Z33, Z34, Z36 |
| ESRD or maintenance dialysis | 585.6, V45.1, V56.0 | N18.6, Z99.2 |
| **Comorbidities†** |  |  |
| Diabetes | 250 | E10, E11, E13 |
| Chronic kidney disease | 585, 586 | N18, N19 |
| Heart failure | 428 | I50 |
| Prior myocardial infarction | 410, 412 | I21, I22, I25 |
| Cerebrovascular disease | 430–438 | I60–I69 |
| Atrial fibrillation | 427.31 | I48 |
| Chronic obstructive pulmonary disease | 490, 491, 492, 496 | J40–J44 |
| **Outcomes and sensitivity analyses** |  |  |
| Cardiovascular readmission‡ | 401.0, 402.0, 410–414, 428, 430–438, 441 | I16, I20–I25, I50, I60–I69, I71 |
| Injury-related hospitalization (negative control)§ | 800–999 | Codes beginning with S, T, V, W, X or Y |
| Terminal-illness proxy† | 196–199, V66.7 | C77–C80, Z51.5 |

Codes were matched by prefix, so each listed code includes its subcodes.
\*Any diagnosis position; the admission date of the first hospitalization with such a code defined the hypertension anchor.
†Any diagnosis position at hospitalizations admitted on or before the index date.
‡Principal (first-listed) diagnosis of a readmission after discharge from the index hospitalization.
§Any diagnosis position at hospitalizations admitted 1 to 365 days after the index date.
Antihypertensive drug classes were identified by drug name in hospital prescription records with a start date on or before the index date: angiotensin-converting enzyme inhibitors and angiotensin receptor blockers (lisinopril, enalapril, benazepril, captopril, ramipril, fosinopril, quinapril, losartan, valsartan, irbesartan, candesartan, olmesartan, telmisartan); diuretics (hydrochlorothiazide, chlorthalidone, furosemide, torsemide, bumetanide, metolazone, spironolactone, eplerenone, triamterene, amiloride); calcium channel blockers (amlodipine, nifedipine, diltiazem, verapamil, felodipine, nicardipine, isradipine); β-blockers (metoprolol, atenolol, carvedilol, labetalol, propranolol, bisoprolol, nadolol, nebivolol, sotalol); and other agents (hydralazine, clonidine, minoxidil, doxazosin, prazosin, terazosin, methyldopa, isosorbide). The number of antihypertensive drug classes counted these five groups.
ESRD indicates end-stage renal disease; and ICD-9-CM and ICD-10-CM, *International Classification of Diseases, Ninth and Tenth Revisions, Clinical Modification*.

**Supplementary Table S2.**
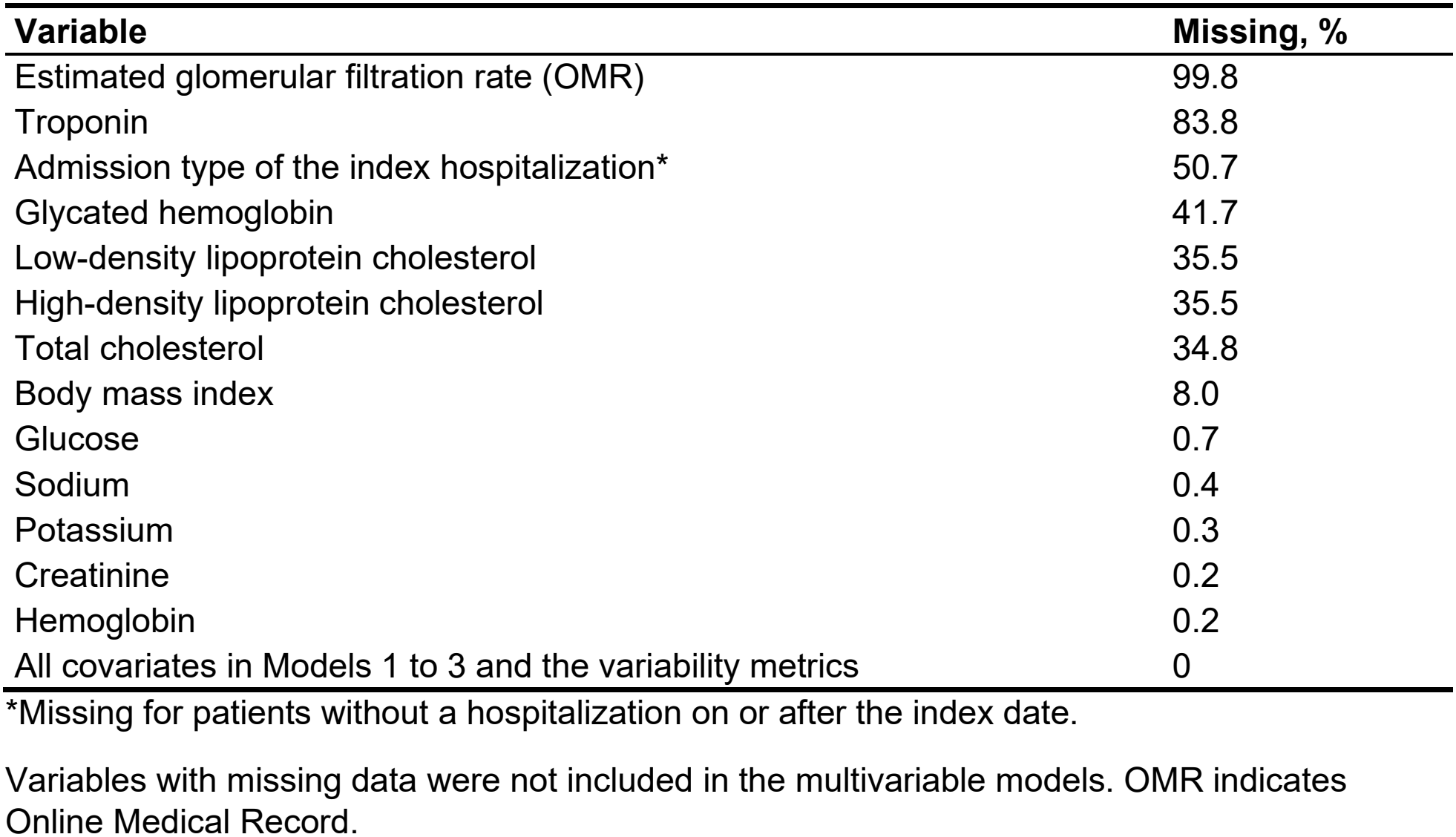
Missing data for candidate covariates in the descriptive cohort (n = 23,778)

**Supplementary Table S3.** Interaction terms between systolic VIM and subgroup variables for 365-day all-cause mortality.

| **Interaction term** | **Ratio of HRs (95% CI)** | **P value** |
|---|---|---|
| VIM × age ≥65 years (vs <65 years) | 1.00 (0.92–1.09) | 0.97 |
| VIM × male sex (vs female) | 0.96 (0.89–1.04) | 0.31 |
| VIM × diabetes (vs no diabetes) | 0.90 (0.83–0.98) | 0.018 |
| VIM × chronic kidney disease (vs none) | 1.00 (0.92–1.09) | 0.99 |
| VIM × mean BP <140/90 mm Hg (vs ≥140/90 mm Hg) | 1.19 (1.06–1.33) | 0.003 |
| VIM × one antihypertensive drug class (vs none) | 0.94 (0.79–1.12) | 0.48 |
| VIM × two classes (vs none) | 0.96 (0.82–1.13) | 0.63 |
| VIM × three or more classes (vs none) | 0.88 (0.75–1.03) | 0.11 |

Each row is from a separate unpenalized Cox model containing the Model 3 covariates, the subgroup variable and the product term between VIM (per 1 SD) and the subgroup variable (23,767 patients; 2,067 deaths). A ratio of HRs above 1 indicates a stronger association in the indicated category than in the reference category. Interaction terms for race could not be estimated reliably and are not reported.
BP indicates blood pressure; HR, hazard ratio; and VIM, variation independent of the mean.

**Supplementary Table S4.** Sensitivity analyses for 365-day all-cause mortality.

| **Analysis** | **Patients** | **Deaths** | **HR (95% CI)** | **P value** |
|---|---|---|---|---|
| Primary analysis (Model 3) | 23,767 | 2,067 | 1.03 (1.02–1.05) | <0.001 |
| **Alternative variability metric\*** |  |  |  |  |
| VIM | 23,767 | 2,067 | 1.03 (1.02–1.05) | <0.001 |
| Standard deviation | 23,767 | 2,067 | 1.02 (1.00–1.04) | 0.029 |
| Coefficient of variation | 23,767 | 2,067 | 1.03 (1.02–1.05) | <0.001 |
| Average real variability | 23,767 | 2,067 | 1.00 (0.98–1.01) | 0.75 |
| **BP data requirements** |  |  |  |  |
| ≥4 BP measurement days* | 20,349 | 1,899 | 1.03 (1.02–1.05) | <0.001 |
| ≥5 BP measurement days* | 17,137 | 1,763 | 1.03 (1.01–1.05) | 0.001 |
| BP span 90–179 days | 3,590 | 638 | 1.06 (1.02–1.09) | 0.002 |
| BP span 180–269 days | 6,603 | 550 | 1.04 (1.01–1.07) | 0.017 |
| BP span 270–365 days | 13,574 | 879 | 1.02 (1.00–1.05) | 0.064 |
| **Timing of death†** |  |  |  |  |
| Deaths at 0–90 days | 23,767 | 1,194 | 1.03 (1.01–1.04) | 0.003 |
| Deaths at 91–180 days | 22,573 | 391 | 1.01 (0.99–1.03) | 0.26 |
| Deaths at 181–365 days | 22,182 | 482 | 1.00 (0.99–1.02) | 0.70 |
| Excluding deaths at 0–90 days* | 22,573 | 873 | 1.01 (0.99–1.03) | 0.17 |
| Excluding deaths at 0–180 days* | 22,182 | 482 | 1.00 (0.99–1.02) | 0.70 |
| **Cohort restriction** |  |  |  |  |
| Mean BP <140/90 mm Hg*‡ | 17,805 | 1,726 | 1.04 (1.02–1.06) | <0.001 |
| Excluding prior ICU stay* | 17,811 | 1,347 | 1.03 (1.01–1.05) | 0.004 |
| Excluding terminal-illness proxy | 21,676 | 1,218 | 1.02 (1.00–1.04) | 0.015 |
| Recorded race only | 11,676 | 1,343 | 1.02 (1.00–1.05) | 0.040 |
| **Additional adjustment** |  |  |  |  |
| Health care utilization proxies§ | 23,767 | 2,067 | 1.03 (1.02–1.05) | <0.001 |

Hazard ratios per 1-SD higher value of the variability metric from Cox models with the Model 3 covariates, fitted with a ridge penalty (lifelines penalizer 0.5).
\*Exposure standardized within the analyzed sample; in the other analyses, VIM was standardized in the 24,576 patients with a qualifying BP series.
†Models for each interval included patients alive at its start and counted deaths within that interval. Excluding deaths at 0 to 90 or 0 to 180 days is equivalent to a landmark analysis at day 90 or day 180.
‡Same patients as the subgroup with mean BP <140/90 mm Hg in Figure 3; the estimates differ slightly because of the different standardization of the exposure.
§Number of BP measurement days, span of BP measurements and comorbidity count.
BP indicates blood pressure; HR, hazard ratio; ICU, intensive care unit; and VIM, variation independent of the mean.

**Supplementary Table S5.** Tests of the proportional hazards assumption for Model 3.

| **Model term** | **χ<sup>2</sup> (1 df)** | **P value** |
|---|---|---|
| Insurance status: unknown | 7.79 | 0.005 |
| Race: unknown | 7.72 | 0.005 |
| Race: White | 6.00 | 0.014 |
| Insurance status: Medicare | 3.66 | 0.056 |
| Insurance status: other | 1.94 | 0.16 |
| Systolic VIM (per 1 SD) | 1.17 | 0.28 |
| Race: Asian, South East Asian | 1.05 | 0.31 |
| Age | 0.97 | 0.32 |
| Mean systolic BP | 0.69 | 0.41 |
| Race: Black or African American | 0.68 | 0.41 |
| Heart failure | 0.62 | 0.43 |
| ACE inhibitor or ARB | 0.54 | 0.46 |
| Prior ICU stay | 0.48 | 0.49 |
| Cerebrovascular disease | 0.37 | 0.54 |
| Race: White, Brazilian | 0.31 | 0.58 |
| Calendar period: 2017–2019 | 0.31 | 0.58 |
| Race: Asian, Asian Indian | 0.24 | 0.62 |
| Race: Hispanic or Latino, Puerto Rican | 0.24 | 0.62 |
| β-Blocker | 0.23 | 0.63 |
| Race: Native Hawaiian or other Pacific Islander | 0.21 | 0.65 |
| Atrial fibrillation | 0.21 | 0.65 |
| Race: Asian | 0.20 | 0.66 |
| Race: Hispanic or Latino, Mexican | 0.13 | 0.71 |
| Male sex | 0.12 | 0.73 |
| Calendar period: 2011–2013 | 0.12 | 0.73 |
| Race: Hispanic or Latino, Cuban | 0.11 | 0.74 |
| Race: White, Eastern European | 0.11 | 0.74 |
| Race: Hispanic or Latino, Central American | 0.08 | 0.77 |
| Calendar period: 2014–2016 | 0.08 | 0.78 |
| Race: Hispanic or Latino | 0.04 | 0.84 |

Tests based on scaled Schoenfeld residuals with rank-transformed time for the penalized Model 3 (23,767 patients; 2,067 deaths). The 30 terms with the smallest P values are shown; all remaining terms had P ≥0.84. Indicator terms are contrasted with the first category in alphabetical order (race, American Indian or Alaska Native; insurance status, Medicaid; calendar period, 2008–2010; sex, female). Unknown race and insurance status largely identify patients without an index hospitalization.
ACE indicates angiotensin-converting enzyme; ARB, angiotensin receptor blocker; BP, blood pressure; df, degrees of freedom; ICU, intensive care unit; and VIM, variation independent of the mean.

**Supplementary Figure S1.**
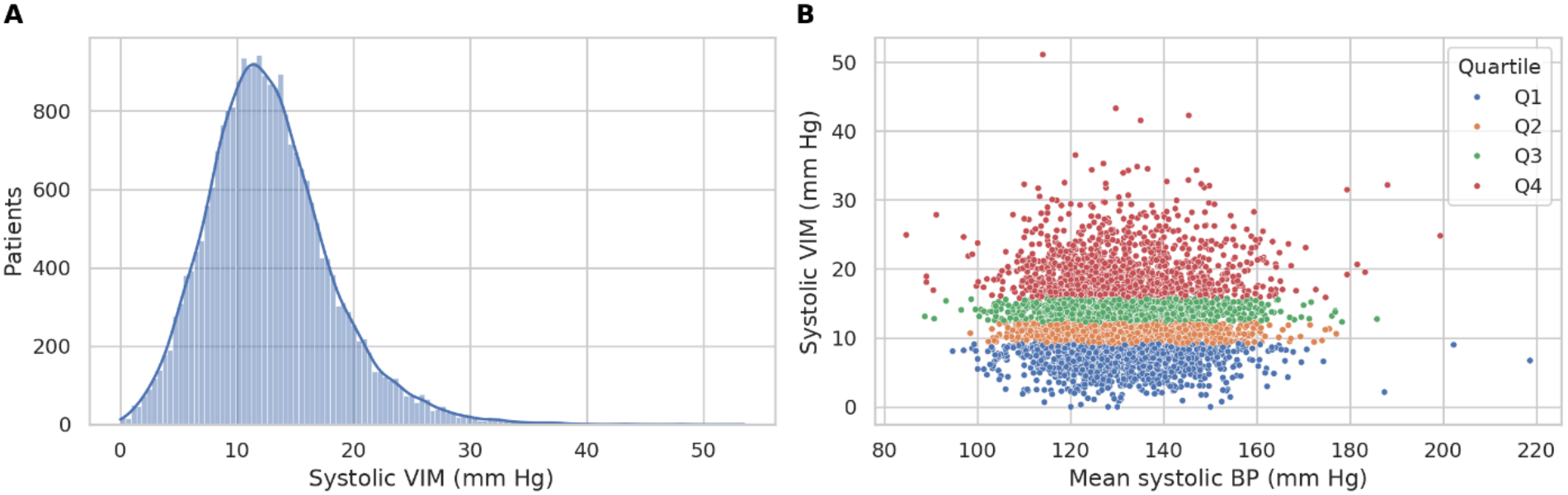
Distribution of systolic variation independent of the mean (VIM) and its relationship with mean systolic blood pressure (BP). **A**, Distribution of VIM, with a kernel density estimate, in the 24,576 patients with a qualifying BP series. **B**, VIM vs mean systolic BP in a random sample of 5,000 of these patients, colored by VIM quartile. VIM is expressed on the scale of the SD (mm Hg).

**Supplementary Figure S2.**
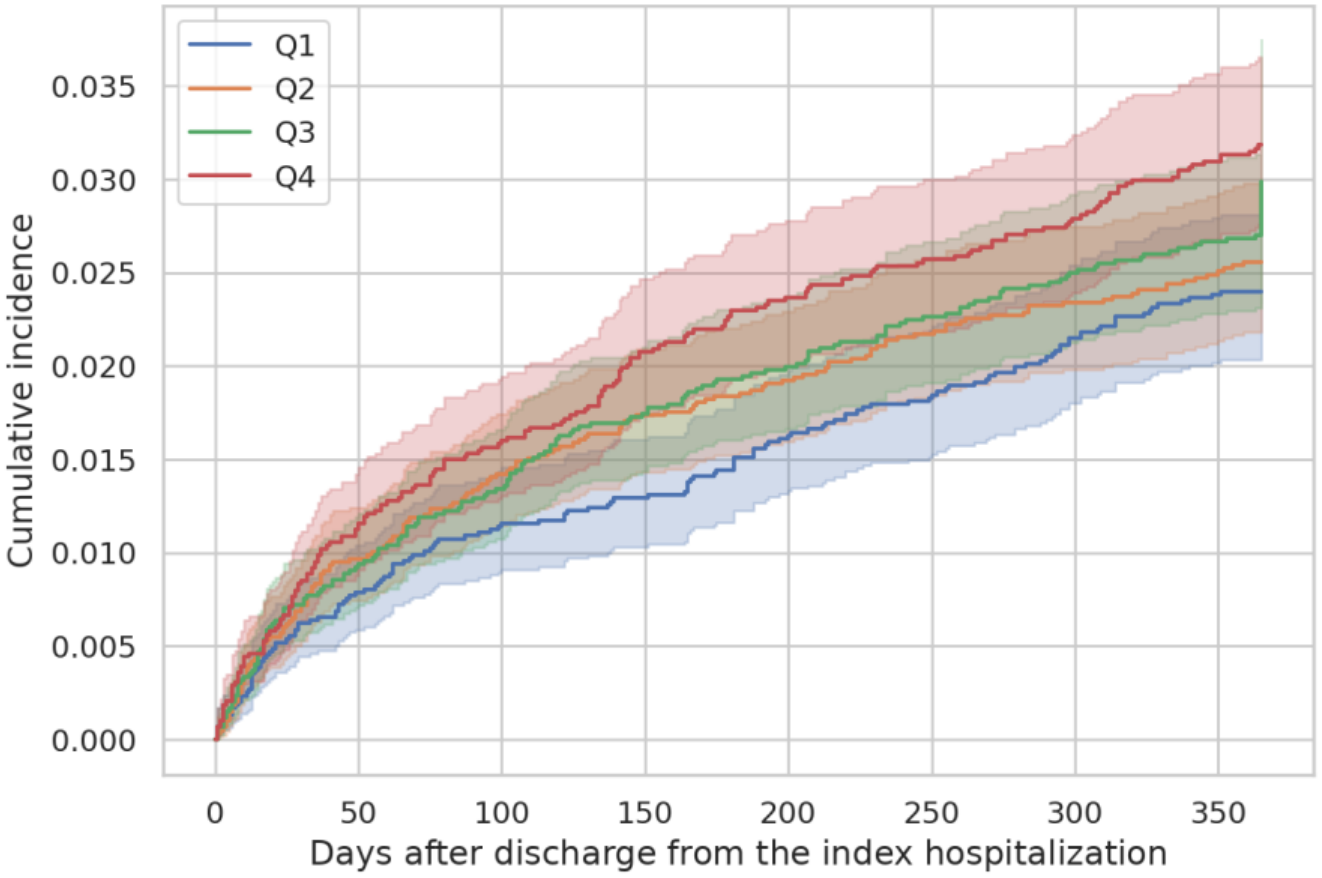
Cumulative incidence of cardiovascular readmission by quartile (Q) of systolic variation independent of the mean in the descriptive cohort (n = 23,778). Aalen–Johansen estimates with death as a competing event; shaded bands are 95% CIs. Time is measured from discharge of the index hospitalization; patients without an index hospitalization contributed no events.

**Supplementary Figure S3.**
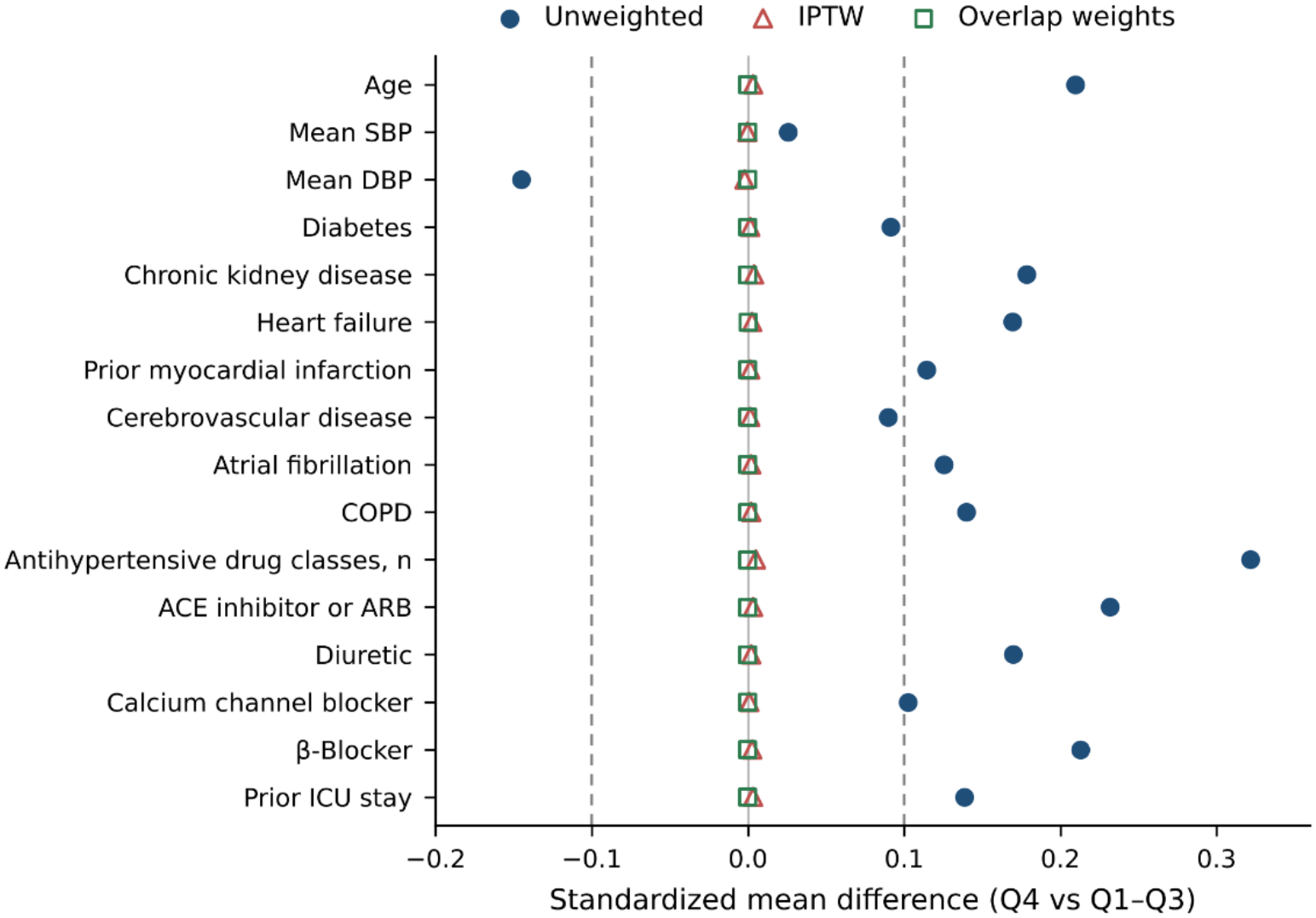
Covariate balance between patients in the highest quartile (Q4) of systolic variation independent of the mean and those in Q1 to Q3 before and after propensity score weighting. Standardized mean differences (SMDs) are shown for the numeric covariates of the propensity score model without weighting, with inverse probability of treatment weighting (IPTW) and with overlap weighting; weighted SMDs use the unweighted pooled SD. Dashed lines mark SMDs of −0.10 and 0.10. Sex, race, insurance status and calendar period were also included in the propensity score model. ACE indicates angiotensin-converting enzyme; ARB, angiotensin receptor blocker; COPD, chronic obstructive pulmonary disease; DBP, diastolic BP; ICU, intensive care unit; and SBP, systolic BP. Analytic cohort: n = 23,767.

## Notes

### Competing Interest Statement

The authors have declared no competing interest.

## References

1. World Health Organization, Global report on hypertension: the race against a silent killer. 2023, World Health Organization: Geneva.

2. Mills, K.T., A. Stefanescu, and J. He, The global epidemiology of hypertension. Nature Reviews Nephrology, 2020. 16(4): p. 223–237.

3. Whelton, P.K., et al., 2017 ACC/AHA/AAPA/ABC/ACPM/AGS/APhA/ASH/ASPC/NMA/PCNA guideline for the prevention, detection, evaluation, and management of high blood pressure in adults: a report of the American College of Cardiology/American Heart Association Task Force on Clinical Practice Guidelines. Journal of the American College of Cardiology, 2018. 71(19): p. e127–e248.

4. McEvoy, J.W., et al., 2024 ESC Guidelines for the management of elevated blood pressure and hypertension. European Heart Journal, 2024. 45(38): p. 3912–4018.

5. Rothwell, P.M., et al., Prognostic significance of visit-to-visit variability, maximum systolic blood pressure, and episodic hypertension. Lancet, 2010. 375(9718): p. 895–905.

6. Muntner, P., et al., The relationship between visit-to-visit variability in systolic blood pressure and all-cause mortality in the general population: findings from NHANES III, 1988 to 1994. Hypertension, 2011. 57(2): p. 160–166.

7. Muntner, P., et al., Visit-to-visit variability of blood pressure and coronary heart disease, stroke, heart failure, and mortality: a cohort study. Annals of Internal Medicine, 2015. 163(5): p. 329–338.

8. Mehlum, M.H., et al., Blood pressure variability and risk of cardiovascular events and death in patients with hypertension and different baseline risks. European Heart Journal, 2018. 39(24): p. 2243–2251.

9. Diaz, K.M., et al., Visit-to-visit variability of blood pressure and cardiovascular disease and all-cause mortality: a systematic review and meta-analysis. Hypertension, 2014. 64(5): p. 965–982.

10. Stevens, S.L., et al., Blood pressure variability and cardiovascular disease: systematic review and meta-analysis. BMJ, 2016. 354: p. i4098.

11. Gosmanova, E.O., et al., Association of systolic blood pressure variability with mortality, coronary heart disease, stroke, and renal disease. Journal of the American College of Cardiology, 2016. 68(13): p. 1375–1386.

12. Kim, M.K., et al., Associations of variability in blood pressure, glucose and cholesterol concentrations, and body mass index with mortality and cardiovascular outcomes in the general population. Circulation, 2018. 138(23): p. 2627–2637.

13. Parati, G., et al., Blood pressure variability: methodological aspects, clinical relevance and practical indications for management – a European Society of Hypertension position paper. Journal of Hypertension, 2023. 41(4): p. 527–544.

14. Webb, A.J.S., et al., Effects of antihypertensive-drug class on interindividual variation in blood pressure and risk of stroke: a systematic review and meta-analysis. Lancet, 2010. 375(9718): p. 906–915.

15. Muntner, P. and E.B. Levitan, Visit-to-visit variability of blood pressure: current knowledge and future research directions. Blood Pressure Monitoring, 2013. 18(4): p. 232–238.

16. Kronish, I.M., et al., The association between antihypertensive medication nonadherence and visit-to-visit variability of blood pressure: findings from the Antihypertensive and Lipid-Lowering Treatment to Prevent Heart Attack Trial. Hypertension, 2016. 68(1): p. 39–45.

17. Ye, J., H. Chen, and M. Abu Hashish, Climate change and hypertension: global trends, temporal patterns, and regional insights. Frontiers in Climate, 2026. 8: p. 1703142.

18. Schutte, A.E., A. Kollias, and G.S. Stergiou, Blood pressure and its variability: classic and novel measurement techniques. Nature Reviews Cardiology, 2022. 19(10): p. 643–654.

19. Muntner, P., et al., Measurement of blood pressure in humans: a scientific statement from the American Heart Association. Hypertension, 2019. 73(5): p. e35–e66.

20. Howard, S.C. and P.M. Rothwell, Reproducibility of measures of visit-to-visit variability in blood pressure after transient ischaemic attack or minor stroke. Cerebrovascular Diseases, 2009. 28(4): p. 331–340.

21. Levitan, E.B., et al., Blood pressure measurement device, number and timing of visits, and intra-individual visit-to-visit variability of blood pressure. Journal of Clinical Hypertension, 2012. 14(11): p. 744–750.

22. Ye, J., et al., Characteristics and Patterns of Retention in Hypertension Care in Primary Care Settings From the Hypertension Treatment in Nigeria Program. JAMA Network Open, 2022. 5(9): p. e2230025–e2230025.

23. Ye, J. and A. Song, Retention and loss to follow-up among patients with hypertension in primary care: a multi-practice cohort study. medRxiv, 2026: p. 2026.05.10.26352856.

24. Goldstein, B.A., et al., Controlling for informed presence bias due to the number of health encounters in an electronic health record. American Journal of Epidemiology, 2016. 184(11): p. 847–855.

25. Sandhu, R., et al., Predicting the Absence and Gaps in Recorded Blood Pressure Follow-up Among Patients With Hypertension. medRxiv, 2026: p. 2026.10.26.26366569.

26. Delgado, J., et al., Blood pressure trajectories in the 20 years before death. JAMA Internal Medicine, 2018. 178(1): p. 93–99.

27. Johnson, A.E.W., et al., MIMIC-IV, a freely accessible electronic health record dataset. Scientific Data, 2023. 10(1): p. 1.

28. Johnson, A., et al., MIMIC-IV. 2023, PhysioNet.

29. Goldberger, A.L., et al., PhysioBank, PhysioToolkit, and PhysioNet: components of a new research resource for complex physiologic signals. Circulation, 2000. 101(23): p. e215–e220.

30. von Elm, E., et al., The Strengthening the Reporting of Observational Studies in Epidemiology (STROBE) statement: guidelines for reporting observational studies. PLoS Medicine, 2007. 4(10): p. e296.

31. Benchimol, E.I., et al., The REporting of studies Conducted using Observational Routinely-collected health Data (RECORD) statement. PLoS Medicine, 2015. 12(10): p. e1001885.

32. Mena, L., et al., A reliable index for the prognostic significance of blood pressure variability. Journal of Hypertension, 2005. 23(3): p. 505–511.

33. Austin, P.C., Balance diagnostics for comparing the distribution of baseline covariates between treatment groups in propensity-score matched samples. Statistics in Medicine, 2009. 28(25): p. 3083–3107.

34. Cox, D.R., Regression models and life-tables. Journal of the Royal Statistical Society: Series B (Methodological), 1972. 34(2): p. 187–202.

35. Grambsch, P.M. and T.M. Therneau, Proportional hazards tests and diagnostics based on weighted residuals. Biometrika, 1994. 81(3): p. 515–526.

36. Durrleman, S. and R. Simon, Flexible regression models with cubic splines. Statistics in Medicine, 1989. 8(5): p. 551–561.

37. Verweij, P.J.M. and H.C. Van Houwelingen, Penalized likelihood in Cox regression. Statistics in Medicine, 1994. 13(23-24): p. 2427–2436.

38. Davidson-Pilon, C., lifelines: survival analysis in Python. Journal of Open Source Software, 2019. 4(40): p. 1317.

39. Fine, J.P. and R.J. Gray, A proportional hazards model for the subdistribution of a competing risk. Journal of the American Statistical Association, 1999. 94(446): p. 496–509.

40. Austin, P.C., D.S. Lee, and J.P. Fine, Introduction to the analysis of survival data in the presence of competing risks. Circulation, 2016. 133(6): p. 601–609.

41. Rosenbaum, P.R. and D.B. Rubin, The central role of the propensity score in observational studies for causal effects. Biometrika, 1983. 70(1): p. 41–55.

42. Li, F., K.L. Morgan, and A.M. Zaslavsky, Balancing covariates via propensity score weighting. Journal of the American Statistical Association, 2018. 113(521): p. 390–400.

43. Austin, P.C. and E.A. Stuart, Moving towards best practice when using inverse probability of treatment weighting (IPTW) using the propensity score to estimate causal treatment effects in observational studies. Statistics in Medicine, 2015. 34(28): p. 3661–3679.

44. Dafni, U., Landmark analysis at the 25-year landmark point. Circulation: Cardiovascular Quality and Outcomes, 2011. 4(3): p. 363–371.

45. Lipsitch, M., E. Tchetgen Tchetgen, and T. Cohen, Negative controls: a tool for detecting confounding and bias in observational studies. Epidemiology, 2010. 21(3): p. 383–388.

46. VanderWeele, T.J. and P. Ding, Sensitivity analysis in observational research: introducing the E-value. Annals of Internal Medicine, 2017. 167(4): p. 268–274.

47. Zhang, S., et al., Machine learning-based mortality prediction in critically ill patients with hypertension: comparative analysis, fairness, and interpretability. Frontiers in Artificial Intelligence, 2025. 8: p. 1686378.

48. Zhang, Z. and J. Ye, Predicting mortality in critically ill patients with hypertension using machine learning and deep learning models. Frontiers in Cardiovascular Medicine, 2025. 12: p. 1568907.

49. Chen, H. and J. Ye, Machine Learning Prediction of Blood Pressure Control in Patients With Hypertension and Heart Failure Using Longitudinal Clinical Data. medRxiv, 2025: p. 2025.12. 25.25343007.

50. Chen, H. and J. Ye, Latent Class Trajectory Phenotypes of Longitudinal Visit and Follow-up Patterns Among Patients with Hypertension. medRxiv, 2026: p. 2026.07.22.26358744.

51. Ye, J., et al., Interventions and contextual factors to improve retention in care for patients with hypertension in primary care: Hermeneutic systematic review. Preventive Medicine, 2024: p. 107880.

52. Ye, J., et al., Community-Based Participatory Research and System Dynamics Modeling for Improving Retention in Hypertension Care. JAMA Network Open, 2024. 7(8): p. e2430213–e2430213.

